# “You asked me to do this method but now you don’t respect it”. A Qualitative Analysis of Reproductive Coercion and Gender-Based Violence Experiences in Mauritius

**DOI:** 10.64898/2026.12.22.26370975

**Authors:** Awa Youm, Morgan D. Wright, Jean D.S. Frédéric, Rachelle Rosario, Marie Chan Sun, Heather L. McCauley, Subasri Narasimhan

**Affiliations:** Fulbright Visiting Researcher, Department of Sociology, University of Mauritius Réduit, Mauritius; School of Social Work, Michigan State University, East Lansing, MI, USA; Faculté de Médecine, Université de Lyon, Lyon, France; Faculty of Medicine and Health Sciences, University of Mauritius, Réduit, Mauritius; College of Social Work, University of Kentucky, Lexington, KY, USA; Rollins School of Public Health, Emory University, Atlanta, GA, USA

**Keywords:** Reproductive coercion, Mauritius, intimate partner violence, qualitative research, reproductive health, gender-based violence, domestic violence, fertility awareness-based methods

## Abstract

Reproductive coercion (RC) refers to behaviors intended to control another person’s reproductive decision-making or pregnancy outcomes (e.g., contraceptive sabotage, condom manipulation, threats to end a relationship, sexual assault). No research on RC exists in Mauritius, a multiethnic and multicultural island of 1.2 million people, where approximately one in four women experience gender-based violence (GBV). Studies have documented that in Mauritius, patriarchal norms reinforce gender hierarchies, economic dependence, and control within relationships. Between September and November 2022, we conducted semi-structured in-depth interviews. We used thematic analysis to explore experiences and manifestations of RC and GBV, including the different perpetrators. RC in Mauritius closely resembled patterns documented in the literature. It involved contraceptive control and pregnancy pressure, co-occurred with other forms of violence and coercion, and was embedded in social norms. Coercion within fertility awareness-based (FAB) methods emerged as a salient theme: partners disregarded agreed periods of abstinence during ovulation or failed to withdraw. Reproductive pressure also came from healthcare providers, in-laws, and family members. Some women faced provider bias based on marital status, religion, and age, which created barriers to care. Women also showed resilience, using covert contraception, asking relatives to store contraceptives, and continuing to seek reproductive services regardless of partner support. These findings demonstrate that RC operates within an interconnected system of relationships, systems and social norms. Future research should examine RC within FAB methods and identify modalities for survivors to exercise autonomy without fear of retaliation, particularly in small, interconnected communities like those in Mauritius.

**Plain language summary:** Reproductive coercion (RC) means controlling another person’s choices about birth control or pregnancy. RC has not been studied before in Mauritius, where about one in four women there experience gender-based violence (GBV). GBV is violence or abuse aimed at someone because of their gender.

Between September and November 2022, we interviewed women in Mauritius about their experiences with RC and GBV. Their stories were like those found in other research. Partners controlled or interfered with birth control, or pushed women to become pregnant. This often happened alongside other kinds of violence. Beliefs about traditional roles for women in relationships and society also shaped RC.

Many women used fertility awareness-based (FAB) methods, which track fertile days so couples can avoid sex or pregnancy during that time. Some women said their partners ignored the agreed days to avoid sex or did not pull out in time. Health care providers, in-laws, and other relatives also pressured women about pregnancy and birth control. Some providers treated women unfairly because of their marital status, religion, or age.

Still, women found ways to protect their choices. They used birth control in secret, asked relatives to keep it safe, and went to health services even without their partners’ support.

RC does not happen only between two people. Relationships, the health system, and social beliefs shape it. Future research should look at coercion within FAB methods. It should also explore ways for survivors to make their own choices without fear of punishment, especially in small, close-knit communities.

## Introduction

Gender-based violence (GBV) is a global issue, characterized by physical, mental or sexual abuse, threats, coercion and other acts that infringe upon the fundamental human rights of women and girls. Worldwide, nearly one in three women, approximately 840 million women and girls, have experienced physical or sexual violence by an intimate partner in their lifetime.^1–3^ Among African countries, Mauritius has experienced persistent issues with GBV. Mauritius is a small island of approximately 1.2 million off the eastern coast of Africa.^4, 5^ Originally uninhabited, the island developed into a multiethnic and multicultural nation through both forced and voluntary migration from India, other regions of Africa, Europe, and China.^6^ Mauritius embodies a diverse heritage through strong ethnocultural identities and traditions (e.g., religion).^7^

Approximately one in four Mauritian women experience some form of GBV while rates of femicide hold steady across time with 13 women killed in 2024.^8, 9^ Domestic violence (DV) rates also increased five-fold during the COVID-19 lockdowns in 2020 when compared to rates from 2018 and 2019.^10^ The Mauritian government has participated in both international and domestic initiatives to combat GBV, yet it remains a critical public health problem.^11–14^ The law and legal protections in Mauritius are sometimes limited and inadequately defined for the protection of women. For example, there are a lack of policies to address specific forms of abuse such as economic abuse.^11, 15^ Furthermore, prosecution and conviction rates for GBV cases in the country are low.^11^ Qualitative studies point to the societal underpinnings of GBV with participants stating that DV happens as a result of patriarchal values in Mauritius, which reinforce gender hierarchies within relationships, resulting in economic inequality/dependence, sexual abuse justified by viewing sex as a marital obligation, and possessiveness or controlling behaviors in relationships.^16, 17^

These gendered power dynamics are relevant to reproductive health and family planning, where contraceptive decisions are made within the context of relationships. As of 2023, the most common method of contraception in Mauritius was the symptothermal method, a fertility awareness-based (FAB) method used by 47.9% of individuals using family planning.^18^ FAB methods are non-hormonal and often involve monitoring menstrual cycle days or physiological signs of ovulation to identify the fertility window and avoid unprotected sex during those days.^19^ Because these methods rely on avoiding sex during fertile days, they may depend on a partner’s cooperation, which could be difficult where sex is viewed as a relational obligation and partners exert control in relationships. In contrast, among individuals adopting contraception for the first time in 2023, the 3-month injectable (Depo-Provera), ranked highest at 24.0%, followed by the oral contraceptive pill (21.2%) and tubal ligation (17.2%).^18^

To date, no research has been conducted in Mauritius on reproductive coercion (RC), or specific behaviors intended to control another person’s reproductive decision-making or pregnancy outcomes, including threats to end a relationship, contraceptive sabotage, condom manipulation, and sexual assault.^20–22^ While RC is typically conceptualized as an interpersonal experience, it is shaped by social norms, societal structures (e.g., patriarchy), and systems that ultimately impede women’s reproductive freedom and promote gender inequality, which underscores the necessity of research on RC conducted in specific regional contexts.^20, 23^ Studies conducted in African countries pinpoint that age, economic inequality within a relationship, children from another relationship and relational factors (e.g., partner’s wish for a child) have been associated with increased risk of RC.^24–27^ Economic concerns and social norms that define women primarily as obedient wives, responsible for childbearing, can be used to allow men to make unilateral decisions on reproduction within their relationships.^28, 29^ Furthermore, healthcare providers can exacerbate RC either by undermining patient confidentiality (e.g., revealing contraceptive use to a partner) or perpetrating coercion through withholding specific types of care or information.^28, 30, 31^ This qualitative study explored experiences and manifestations of RC and GBV in Mauritius, including the different perpetrators of RC.

To situate this study within its broader social context, it is important to understand how religion, race, and state classification overlap in Mauritius. Official census categories, lived racialized identities, and religious affiliation do not map neatly onto one another.^32^ Christianity, primarily Roman Catholicism, is practiced by about a third of the population. In everyday speech, however, “Christian” is most often used to mean “Creole,” so religion and race are closely linked.^32^ This link is tied to colonial history and to *le malaise créole*.^33, 34^ The term describes the continuing political marginalization and socioeconomic inequity experienced by Creoles of mixed, African, or Malagasy descent.^33, 34^ Official classifications place the Creole community within the larger “general population” group, which can obscure these inequities. Our participants were primarily Christian and Creole, so this context matters for interpreting the findings. They also likely represent an even more marginalized subgroup of Creoles, of low income (see Table 1). Their experiences of RC should be read in light of these intersecting vulnerabilities.

**Table 1.** Demographic characteristics of interview participants.

| **Characteristics** | **N** |
|---|---|
| **Age (y)** |  |
| 18-24 | 8 |
| 25-34 | 4 |
| 35-44 | 1 |
| 45-54 | 4 |
| 55-64 | 2 |
| **Languages Spoken<sup>a</sup>** |  |
| Creole | 18 |
| English | 3 |
| French | 7 |
| Urdu | 1 |
| **Education** |  |
| Primary school | 5 |
| Secondary school | 12 |
| Post-secondary school | 1 |
| Vocational/technical or professional school | 1 |
| **Employment Status** |  |
| Full-time employee | 3 |
| Part-time employee | 3 |
| Unemployed, seeking employment | 4 |
| Unemployed, not seeking employment | 3 |
| Homemaker | 5 |
| Unable to work | 1 |
| **Relationship Status** |  |
| Single, never married | 8 |
| Married | 5 |
| Divorced/separated | 3 |
| Unmarried, living with a partner | 3 |
| **Religion** |  |
| Christian | 14 |
| Adventist | 1 |
| Catholic | 6 |
| Christian (non-specified) | 4 |
| Pentecostal | 2 |
| Roman Catholic | 1 |
| Muslim | 2 |
| Other | 3 |
| Atheist | 1 |
| Other (non-specified) | 2 |
| **Monthly Household Income<sup>b</sup>** |  |
| 0-10,000 Mauritian Rupees<br>(0-213 USD) | 11 |
| 11,000-15,000 Mauritian Rupees<br>(233.89-318.95 USD) | 6 |
| 16,000-20,000 Mauritian Rupees<br>(340.21-425.26 USD) | 1 |
| 21,000-30,000 Mauritian Rupees<br>(446.52-637.89 USD) | 0 |
| 31,000-40,000 Mauritian Rupees<br>(659.15-850.52 USD) | 1 |

**<sup>a</sup>** Participants reported multiple languages and were permitted to select more than one response; therefore, the total proportion exceeds 100%.
**<sup>b</sup>** One United States Dollar (USD) is equivalent to 47.03 Mauritian Rupees (MUR). The median monthly household income in Mauritius is 45,000 MUR, approximately 956 USD.

## Methods

### Study design

This cross-sectional qualitative study was designed to document women’s experiences with RC and GBV in Mauritius. We report our data according to the Standards for Reporting Qualitative Research (SRQR).^35^

### Positionality statement

Our research team was multidisciplinary, including physicians, social work doctoral students, professors, and researchers in public health, policy, and the social sciences. The team included Mauritian, Asian American, Senegalese American, and American researchers. Team members brought expertise in mixed methods, community-engaged research, intimate partner violence, and sexual and reproductive health, as well as direct experience working with people experiencing IPV and RC. Our diverse identities, disciplinary training, and experiences informed our understanding of the data and participant narratives, and we engaged in ongoing reflexivity throughout the study.

### Sample, recruitment and data collection

Between September and November 2022, researcher AY conducted semi-structured in-depth interviews with adult women across six out of nine districts in Mauritius.^36^ Participants were purposively recruited through partnerships that were established with six reproductive health, gender-focused, and community-based organizations. To ensure a diverse range of perspectives, the selected partner organizations represented multiple regions, communities, and demographics in Mauritius. Before data collection, AY met with respective organization members to explain the study’s relevance to the Mauritian context, the scope of the study, and answer any questions.

To determine the eligibility of participants, a revised version of the validated reproductive coercion scale was utilized and modified to fit the context of Mauritius.^37^ Revisions included adding questions that encompass women who made use of other methods of contraception not included in the scale, such as FAB methods. Individuals were pre-screened privately for inclusion. Eligibility was established if participants 1. identified as woman 2. were age 18 and above 3. responded “yes” to at least one of the lifetime RC screening questions. AY developed an initial semi-structured interview guide, in French and English which was subsequently edited based on feedback from HLM from the United States along with MCS and SF from Mauritius. The interview guide questions were formulated in an open-ended manner and explored experiences of coercion, GBV, community perceptions of sexual and reproductive health, and knowledge/understanding of contraceptive methods.

Participants who screened into the study based on the inclusion criteria were moved to the next phase of the project, which entailed obtaining and going over the participant information sheet and informed consent form. Participants had the opportunity to ask questions prior to enrolling into the study and were provided with a copy of all consent documents. Once written consent was obtained, participants filled out a Qualtrics demographic questionnaire. All interviews were recorded, with the verbal consent of participants and conducted in French or English. Participants responded in French, Mauritian Creole, Urdu or English. In some circumstances community health workers were present to provide participants with emotional support and/or translation from French or English to Mauritian Creole or Urdu. AY conducted and audio-recorded 21 interviews, which lasted on average between 30 and 45 minutes. One interview was excluded due to poor audio quality, which prevented reliable transcription, and a second was excluded due to participant ineligibility. Consequently, 19 interviews were included in the final analysis. Seventeen interviews were conducted the same day while two were scheduled for another date to accommodate the participant’s schedule or ensure enough time to think about participating in the study had occurred. Interviews were conducted until saturation was reached, which was determined when interviews were no longer emerging with new themes or insights.

### Setting

Interviews took place in a range of locations based on the preference and comfort of participants. These included and are not limited to community centers, conference rooms, participant homes, and virtually via Zoom. Participants did not receive monetary compensation for their time, because within some organization’s recruitment and screening (although in a private room) took place within a shared environment among a larger group of women, thus financial incentives were omitted to avoid creating perceived inequities or tensions within the setting. Refreshments were instead provided.

### Data Analysis

Audio recordings of interviews conducted in Mauritian Creole, English and French were transcribed verbatim by SF and AY. Mauritian Creole and French interviews were translated into English during transcription, and English interviews were transcribed into English. During the transcription process the data was de-identified and replaced with the participant specific study identification. Transcripts were reviewed against their original audio recording to ensure accuracy before analysis. To preserve the original language and cultural context of the interviews, some phrases and words were retained in their original language, rather than translated. Following the translation, transcription and de-identification, transcripts were uploaded to the qualitative analysis program Dedoose (version 9.2.5).^38^

We used a thematic analysis approach to code the data and identify emerging themes. AY and RR developed a codebook that combined deductive codes, drawn from pre-defined areas of RC in the literature, and inductive codes that emerged from the data. The codebook focused on characterizing RC in the Mauritian context and understanding the social and cultural norms present. After piloting the codebook on a sub-sample of the data, AY and RR met to collapse, expand, and clarify codes. HLM, a third team member, then reviewed the codebook as a final check. AY and RR independently double-coded four transcripts (21%) to assess inter-coder reliability, which was met. Once reliability was met, the remaining transcripts were divided between AY and RR for coding. They continued to meet regularly to discuss and resolve coding questions and discrepancies. To enhance trustworthiness, we discussed emerging themes with members of the research team who have contextual knowledge of Mauritius.

### Ethical considerations

All study instruments and procedures were reviewed and approved by the University of Mauritius Research Ethics Committee (project code: UoMREC/2022/P51) on 29/8/2022. All data, including audio recordings, were stored on password-protected computers and on an encrypted online drive accessible only to the research team. Signed consent forms were stored in a lockable safe place. Participants were informed of the voluntary nature of the study and could withdraw at any time. Written and verbal consent was obtained, and no personal identifying information was collected; each participant was assigned a study number for identification.

## Results

All participants (n=19; **Table 1**) ranged in age from 18 to 64 years, with most participants between 18 to 24 years. The majority identified as Christian (n=14) or Muslim (n=2). Most participants (n=12) completed secondary school as their highest level of education. Employment status included full-time or part-time work (n=6), and most participants were single and never married (n=8). The majority (n=11) reported a monthly household income of 0-10,000 Mauritian Rupees (∼0-213 USD). Overall, participants’ income was below the 2023 median Mauritian household income of 57,000 Mauritian Rupees (∼1,211 USD).^39^

Our analysis yielded four themes which are presented below: 1) Manifestations of RC: contraceptive control and pregnancy pressure, 2) Co-occurrence of RC with other experiences of violence and coercion, 3) Social norms and structural drivers of RC, and 4) Strategies of resistance and autonomy. Together these themes illustrate how RC is experienced across participants in the Mauritian context.

### Manifestations of RC: Contraceptive control and pregnancy pressure

#### Contraceptive control

Participants repeatedly discussed themes related to contraceptive control and pregnancy pressure. Contraceptive control was exerted in many forms, such as verbal persuasion to discourage birth control usage, the refusal to use condoms, accusations of infidelity when asked to use a condom, and direct interference like flushing contraceptive pills. Partners also used anger and violence to control contraceptive use, often in response to participants’ attempts to use family planning. During the interviews, women reported using various contraceptive methods, including pills, injections, FAB methods, and, in some cases, no method as a combination of their choice and at times their partner’s influence. RC was reported across all methods. The following participant shared her experience returning home from a contraceptive injection appointment and the events that occurred after once her partner discovered that she had attended the appointment,

> “One day, in the morning, I was going to attend an appointment for the injection [Depo-Provera]. I already took my [review] card, been to the clinic, had my injection done and was back [home]. I told him: ‘So, I had my injection done today, my hip is aching. I mean I would not be able to have sexual intercourse, my hip is aching’…Then, he asked me why I had this injection. I told him it’s the 3-month injection. He told me: ‘I did not ask you to stop that?’. It was at this moment that he started throwing the dishes. Then… the… baby walker … he threw it at me. Then, he pulled on my hair, hit me and all this.” (18-24 years old, Christian)

Women often reported that their partners tried to talk them out of using birth control. For example, partners told participants not to take their birth control because they needed to have more children, or that birth control would have adverse health effects. Reflecting on instances when her partner discouraged contraceptive use, the following participant describes the specific methods her partner opposed and his preference for having more children,

> “The pills themselves or the condoms…he doesn’t like…he wanted to have children. Also, it’s not good for my health, I can gain weight with them” (18-24 years old, Christian)

In addition, a couple participants experienced forced sex while primarily relying on FAB methods. In discussions regarding partner actions to influence contraceptive choices, one participant described an incident of pregnancy that occurred without her consent,

> “I’ll tell you. Once my husband got me pregnant without my consent. One day I told him, ‘You asked me to do this method [calendar tracking] but now you don’t respect it’…The moments of abstinence.” (45-54 years old, Christian)

Contraceptive refusal also presented itself across participants’ experiences and consisted of participants’ partners objecting to the usage of condoms for reasons such as reduced sensations, and/or actively discouraging them, and often preventing the usage of other family planning methods. One participant reported an instance of condom refusal, which was accompanied by verbal coercion and deception, by her boyfriend who insisted that unprotected sex would not result in pregnancy,

> “In fact, I was still young, I mean I was even younger, and since it was the first time I was doing such kind of things, I told him I was afraid I could become pregnant. Because I still live at my parents’ place. I was afraid. I told him: ‘let’s use the condoms’. He said ‘no’. He doesn’t use that because there is no pleasure in it. Then, I said: ‘If I become pregnant, what would happen?’. He said, ‘You won’t become pregnant’. I told him, ‘we should use the condoms then’. He said that he won’t use that. He does not feel the pleasure with that. Then, I told myself that if I use that he could get angry. It’s better I let go.” (18-24 years old, Other)

For other participants, there was direct interference with family planning methods other than condoms from a partner. One woman who relied on her partner to purchase and obtain her birth control pills reported contraceptive sabotage where her partner actively discarded her birth control pills and subsequently monitored medications obtained at the pharmacy,

> “Once, he found the little box [referring to birth control pills] …He [missed word] outright. Flush, toilet, flush, flush, flush to be sure that it was gone. And then, he stopped giving me money in hand. I would go with him [to the pharmacy]. But every medication he would pick up at the pharmacy he would check and ask…after this instance” (45-54 years old, Christian)

Lastly, a few women reported that their partners accused them of infidelity whenever they asked them to wear a condom. Most of the women who reported experiencing these accusations also went on to describe them as accompanied by physical or sexual violence,

> “Two times. I told him to be careful [to wear a condom], he said I was cheating on him… That I was cheating on him with someone else. I said ‘no’. He asked me why we should be careful at this moment given that we always do it like that… the first time he hit me in the back with an ashtray and, the second time he injured my eyes with a [concrete] block. All because of this.” (18-24 years old, Other)

#### Pregnancy pressure

Among participants, pregnancy pressure was primarily associated with discouraging or preventing the use of contraception, and instances where contraception use was not respected. In describing the circumstances leading to her pregnancy, the following participant recounts experiences of contraceptive interference, and pregnancy pressure,

> “In fact, he did not like children, he did not like children at all. He did not want to have children. But, when I was pregnant for the first time, my daughter, then, he did not allow me to take anything. He told me we should have more children. But, when I got the third one and did not want to have another, he forced me to have another child. Then, I got the last one… it’s because of his blackmailing that I got the little one.” (18-24 years old, Other)

A couple participants also detailed the occurrence of non-consensual forced ejaculation during intercourse,

> “I told him not to cum in me, to cum outside. He told me: ‘Nothing will happen, what are you afraid of?’. Because I was young I did not want to become pregnant. He told me: ‘Let me be, nothing will happen’. I must say, he was angry.” (18-24 years old, Other)

Another participant adding,

> “When we are having sexual intercourse, I know when he is going to cum. Then I push him back. I asked him to step back but he won’t. It ends up with him holding me in place and cum in me anyway… He is not happy at all. You spoil the pleasure, as we say in [Mauritian Creole]. He was enjoying and you ruin it all…Because … he will have the sensation, but when he will pull it out he won’t have the same sensation. That’s why he gets angry. (25-34 years old, Christian)

### Co-occurrence of RC with other experiences of violence and coercion

RC rarely took place in isolation. Participants reported that physical, emotional, financial, and sexual violence often co-occurred with contraceptive control and pregnancy pressure. Additionally, several participants described sexual violence, alongside or immediately after an instance of physical violence. When describing the aftermath of an altercation between her and her former partner, a participant recounted that after she indicated her intention to leave the relationship, the situation escalated to increased violence, forced sex, and ultimately resulted in an unintended pregnancy,

> “[We] already had a fight, [I was] already beaten, eyes (inaudible), rubbing [to alleviate pain], he said ‘turn around’. He knew at this moment I was going to leave him; I was going away the following day…[I] had a lot of injuries on my mouth, broken lips…Following this, I told him I would take my two children with me tomorrow morning, that I was leaving. But I think he already knew, expected that I was leaving him. He flipped me [forced sexual intercourse]. When he flipped me, I got my [second] daughter… But he forced me…[I] did not expect to have a second but…” (18-24 years old, Christian)

Many participants also described that financial dependence on their partner contributed to a power imbalance, which in many cases factored into coerced sex. The same participant as above, described feeling obligated to engage in sex, outside of instances of forced sex because he provided her housing and food. She further elaborated that leaving him was not an option at that time due to the presence of her two children and her inability to support them on her own, thus limiting her choices,

> “You don’t have any choice [in your relationship], because you have a baby, and a son…Where would you go with those two children? It’s as if the two children are those who are keeping this link. If there is not that link, I would get a divorce right away. But you don’t have the choice. He’s got a roof, there’s food…” (18-24 years old, Christian)

Participants also reported experiencing emotional blackmail from sexual partners who attempted to coerce them into changing their minds about having a child. This included inducing guilt for not wanting children, verbal coercion during sexual activity, and minimizing the implications of pregnancy. One participant described verbal pressure from the individual with whom she became pregnant, who insisted that she must have a baby with him. She also shares the comments he made on her taking contraceptive pills,

> “[He reacts to me by saying] ‘oh you don’t love me, that’s why you did not want to have a kid. You are taking [contraceptive] pills secretly, this and that secretly…’I told him ‘yeah but it’s my body’…” (25-34 years old, Christian)

Another participant describes instances of housing instability, during which she was provided housing in exchange for sex, and recounts experiences of being coerced into unprotected sex,

> “**Participant:** You know how my life was [talking to educator/translator]. Better not say anything.
>
> **Educator/translator:** No, no, [I] am serious. What is important is--in fact she did not have a place to stay. There were people proposing [to] her to stay at their place, but in exchange for sex. One time, the partner did not want to use condoms. He forced her to go with it and have sexual intercourse.
>
> **Participant:** Yeah, and then I became pregnant [laughter]. I don’t know from whom.” (18-24 years old, Christian)

### Social norms and structural drivers of RC

Participants identified three main social norms in relationships: 1) sexual relations are obligatory in a romantic relationship, 2) wives should be submissive to their husbands, and 3) violence is a routine part of a relationship and should be endured. These norms were exhibited by casual sexual partners, husbands, family members, particularly in-laws, and law enforcement. The following participant describes her husband making her life difficult because of her not wanting to engage in sex. She notes that even with her threatening to involve law enforcement, the expectations and duties tied to being a wife outweighed her desires,

> “Most of the time it was my husband because I was with him for almost 25 years. He was the one who made my life bitter. It wasn’t because of a condom but because I didn’t want to [have sex]. That’s when he said to me, ‘You may not want to, but you have to because you’re my wife’. I told him that I was going to see the authorities. He answered: ‘You can go to anyone you want, I will do it’”. (45-54 years old, Christian)

Another theme that emerged from participants was that as a wife you submit to your husband. This idea was shared both from the lens of advice conveyed from parents to children, grandparents to grandchildren and a larger community dialogue over what is expected from women in relationships. A participant recounted advice from her mother, reflecting a cultural belief that a wife owes her husband children in exchange for his provision of food and other basic necessities,

> “My mom used to tell me… in Mauritius we have a saying we say, when you eat your husband’s rice, you have to give the sack back. The sack of rice he bought for you. So, in other words, it means that he feeds you, you have to give him children. This is her way of rewarding the husband. And every time my mother did that, it hurt me…” (45-54 years old, Christian)

The following participant shares her perspective, anchored in what was shared by a grandparent while adding her own disapproval of that advice,

> “No, you have to be submissive with you[r] husband… that’s what our grandparents tell you have to be submissive with your husband… if your husband slapped you it’s ‘no big deal’… euuh no. That’s not it. It’s serious. Only one slap and this will lead you the wrong way. There should be a stop right here.” (18-24 years old, Christian)

While some women did resist these norms, their opportunities to leave relationships were limited, particularly if they depended on their husbands for financial support and housing. A participant shared expectations within her marriage conveyed by her husband and the presence of financial and home dependency,

> “I don’t know what to say. It’s not easy. Because…I cannot share it with no one. He forced me, I did not want to. I don’t want to have sexual intercourse with him, he forces me because I’m his wife, and I’m in the house…But sometimes I have to let him. What can I do? I am telling him to leave, he doesn’t want to. He told me ‘yes’ but only if, if--I live here. It’s my uncle who gave me a house. And… he told me that as long that I don’t leave this house he will not leave. He will suck the life out of me as long as there is some life in me.” (25-34 years old, Christian)

### Family and in-law influence

The majority of participants reported that their families or their partner’s families attempted to influence or in extreme cases force their reproductive choices. One woman talked about how her family reacted poorly to her decision not to have children and brought up several different cultural norms that she would be breaking if she did not have children,

> “It’s never been a secret for me or like for my family that I do not want kids I don’t intend on having kids, but there’s this has always been met with a lot of backlash from my parents from my siblings everyone it’s been like ‘no you need to have kids’ like you can’t say things like that it’s about what’s gonna happen to our family name and like family tree continuing [chuckles]. Yeah this a whole like this is not about you it’s about us kind of uh discourse about like you know this is not a choice that you make for yourself, and it’s always like oh but if your husband one day wants to have a baby you’re not gonna really. Are you gonna say no?…” (25-34 years old, Muslim)

### Healthcare providers and the healthcare system

Interactions with the healthcare system were varied widely from a nearly equal number of positive and negative experiences with the healthcare system and staff were provided. Positive experiences were attributed to thorough care including background information on treatments and comfort with the healthcare system while negative experiences were due to judgment, a lack of information provided, and refusal to provide contraceptives (either any contraceptives or specific treatments). Additional specific types of negative experiences included discomfort due primarily to age and lack of knowledge and prejudice regarding gender, religion, or marital status that ultimately impacted the treatment that these women received. Interactions were also influenced by women’s knowledge of family planning options which were on a continuum from full knowledge of the options available to no expressing no knowledge of options.

Providers did play a paternal role, often gatekeeping certain contraceptive options from their patients. For example, a woman talked about how she approached her healthcare provider with a request for permanent birth control and was refused her preferred method because the provider deemed her too young,

> “Last time, before I got my last child, I already gave birth to my child. I have been to a gynecologist to “tie and put a tube” [meaning tubal ligation] for not become pregnant again. However, the doctor, gynecologist, said ‘no, you are too young…’”(55-64 years old, Christian)

Another participant discussed how assumptions were made based on background and identity. One participant described her identities as Muslim and unmarried triggered assumptions about her needed health services,

> “I haven’t even had a great service, even if I was paying for it. One, the thing is, Mauritius is very small. So, the first thing is when you’re registering at the physician and they see your name, they’re like ‘oh, you’re Muslim.’ Already, it’s kind of like, there’s an expectation of what kind of sexuality I’m supposed to be having, what kind of reproductive choices I’m supposed to be making…my last visit to the gynecologist. He asked me if I wanted to have kids…like, in the near future, I said ‘no’. And he was like, well, ‘you know, you need to lose weight to be able to have a healthier pregnancy.’---But was just like, oh…You know, the later you go, the harder it’s going to be. It’s a geriatric pregnancy. It was like very kind of like, I didn’t ask for any of this. And I feel like it was a cultural thing as well. It was a Muslim doctor who was seeing a Muslim patient who’s also like providing information that I guess he feels is necessary for me to have at this point…” (25-34 years old, Muslim)

This participant also described that it led to the denial of preventative health services that she wanted because her doctor deemed that she should not be having sex,

> “But also, I’ve had experiences with trying to request a pap smear, which every time you’re the first question they ask you is…Are you married. Because the assumption is that if you’re not married, you’re not having sex and that you do not need a pap smear…they tell you we don’t do it. Especially for women of particular communities, if you’re a Muslim and I think if you’re like Hindu, they tell you that they don’t want to get in trouble with your family and stuff for doing a pap smear…There’s a whole concept of, you know, virginity and all of that stuff. So, they don’t do it. So, I’ve never actually never been able to access a pap smear here. Because I’m not married.” (25-34 years old, Muslim)

### Law enforcement

Law enforcement was also identified as a group that perpetuated social norms leading to unsafe conditions for participants. One participant recounted seeking assistance from a police officer following an incident of physical violence. She described that the officer had contacted her husband. Citing that because her husband had a reputable standing in the community, she was advised to resolve the issue directly with him,

> “I am trying, the best I can, to avoid that my children go through this. There’s a “stop”. There are solutions, there’s the law, there’s everything. We are not saying “yes we are submissive to our husband” at all… I have been to the police station, waiting for 2 hours, in my tears, bleeding from my mouth… ‘Ma’am I know him, he’s a good husband, leave it. When you go back the problem you’ll figure it out. I will talk to him.’ [quoting the police officer] …Then, when I’m back home. They call him ‘Your wife came to the police station’. (18-24 years old, Christian)

A more harrowing experience was recounted by another participant about her child,

> “He stole [taken without permission] the third one…at the hospital and left. I did not hear about him nor seen my child since for one year. The law was not on my side because when I ask them [the police] to look for my child somewhere they did not. After that, when he brought back my child, he blackmailed me so that I resume the relationship with him. Only then I would have my child back. When I did become pregnant--since then I fled and came here.” (18-24 years old, Other)

### Spaces to talk about reproductive health

When participants were asked in who they could confide in to talk about their sexual and reproductive health, including experiences of coercion, many participants highlighted that it was a matter that they held themselves and viewed as privately. For some participants though they were open to discussing they provided advice to other women that lends to normalizing the occurrences of violent or turbulent relationships and the inability to discuss them,

> “When I have a personal issue [referring to her sexual and reproductive health], I stay home. If I have any problem I keep it for myself, I will not share with anyone… Neither my couple issues nor other…Next door, my neighbor…She has a lot of issues, going through a lot of difficulties with her husband. When she comes to complain about it with me, what I tell her…she was happy to have a husband…She must accept how, how he is… What, what is happening [literal translation would be: how it happens]. When she comes at my place to cry, I tell her the multiple issues I went through… It’s like that. We share our difficulties. I tell her that the way she’s talking to me, she should not do that with anyone else. Tomorrow we may not know, someone may steal your husband… Another one can find him [meaning the husband] a good catch. ‘You can lose your husband’ [participant talking to neighbor]. That’s why she stopped. I gave her a good word of advice.” (55-64 years old, Christian)

Some participants described networks within the women in their communities where they could speak about these matters while others confided in the staff at the respective organizations. Other participants described the ability to talk within families and a sense of sexual health being a more normalized topic of conversation. Throughout the interview a theme emerged speaking to the need and desire for safe spaces in which occurrences of coercion and dynamics within relationships can be raised and discussed without judgment.

### Strategies of resistance and autonomy

Participants discussed a wide range of strategies that they used for coping or resisting RC and GBV. Some strategies included leaning on religion for comfort or normalizing the coercion as a subconscious coping strategy. Other strategies centered towards maintaining reproductive autonomy included hiding birth control pills and changing to a more covert family planning method (e.g., injections). Many women also shared stories of resistance and breaking the cycle of violence by refusing to comply with coercion, breaking up with their partner, or talking with their children about relationship safety. Strategies utilized by women who used birth control pills included hiding their pills both at their home or at the home of a trusted family member,

> “He asked me ‘You are taking pills secretly?’ I said ‘no, I don’t go out’ but in fact I go to my mom’s to take my pills in the morning. But it’s as if he knows that I was taking pills but he’s not able to prove it in any sense” (18-24 years old, Christian)

Another participant wanted to involve her partner in her contraceptive pill regimen by asking for reminders if she forgot. However, because he opposed helping with reminders or supporting her chosen contraceptive methods, she decided to continue using contraception without his knowledge,

> “Yes but I took it--I had to take the decision secretly. Because I already. I already talked about it… He told me, ‘What will you do?’. I told him ‘pills’. I talked about pills with him. He said ‘Pills? You have to drink six days. If you miss and all…’. I told him, ‘I forget easily but you can be a reminder for me’. He said: ‘Don’t put that on me’ and all… ‘pills this and that’. Okay. I told him I’ll have the injections. He asked me, ‘Why are you getting injections?’. I answered: ‘I don’t want more children. I don’t want a child.’ He did not answer. He said, ‘No, pills are not good’. He did not answer me. Then, I sat down. I weighed the pros and cons. I went there on my own to have the injections. Till now he does not know. He does not know that till now I’m still having injections--I mean now I stopped that.” (18-24 years old, Other)

A participant who had not yet begun injections, but was monitoring periods of ovulation described a process of offering excuses to avoid anger from her partner for not wanting to engage in sex,

> “See, when I was ovulating, when I was not yet on injections, when I was ovulating I did not engage in a sexual intercourse. Because I knew that I was at high risk of becoming pregnant. No sexual intercourse for four to five days… But I make up excuses just to avoid any sexual intercourse. Even then he was getting angry…Sometimes I say my stomach is aching, or my caesarean is aching… Things like that to avoid sexual intercourse, to avoid becoming pregnant.” (18-24 years old, Other)

Amongst some participants, there was some discussion about how reproductive coercion and compliance became normalized in their relationships. A common reaction was surrendering to the coercion for a variety of reasons. Including wanting to stop violence or feeling like they had no other choice,

> “He even hit me so he could do it [have sex], insult me, humiliate me. Just to have… But when he hits me, then I had no choice. I had no choice but to let this little thing happen.” (45-54 years old, Christian)

Cultural factors played into the decision to surrender to coercion as well, specifically the view that women are obligated to have sex with their husbands. Another woman described compliance with forced sexual intercourse because she and her partner are married and share the same house, making intercourse culturally expected. She also indicated that she had no one to talk to about the incidents,

> “You tell yourself that you have to do it [have sex] because the person … I said to myself the person wants to do it, you don’t want to do it. You’re tired, you don’t want to. But you’re going to be there. You’re going to do [inaudible]. You see? Yes, that’s true…” (18-24 years old, Christian)

### Autonomy

The topic of autonomy largely appeared when participants were asked about who manages their sexual and reproductive health. This question uncovered many ways in which women took charge of their reproductive health. Autonomy looked like leaving a relationship that was damaging and toxic, taking contraceptive methods routinely (even without the involvement/knowledge and/or approval of a partner), being the one to suggest the usage of contraceptives, refusing to engage in sexual relations unless certain conditions were met (use of contraception, STI testing, etc.) and boundary setting.

Another aspect that emerged under autonomy was the prioritization of health by participants. The following participants describe,

> “I take my medication all the time. I keep my appointments…Yeah, I manage my life with my treatments.” (45-54 years old, Other)
>
> “For me, when I decide to have sexual intercourse with someone, or take my review card to have my injection done or use condoms.” (18-24 years old, Christian)

Participants also described the process of leaving a harmful relationship as a form of autonomy. Reasons for leaving were often tied to the desire to have a healthier/better environment for their children or for themselves. A participant talked about the many instances of escalating violence within her relationship. One of which was being physically threatened with an object. She describes that since that day she left the relationship,

> “Not just once, several times. I even witnessed the horror, the horrors he made me endure. In fact, when he came home, he would drink, he took a cutter [box cutter] and pressed it against my throat. But thank God, at that moment, someone came in…Of the family. They came in right on time. Otherwise, I wouldn’t have been here today. Since that day, I dumped him. I left. Good riddance.” (45-54 years old, Christian)

Another participant describes leaving because she felt the home environment was not appropriate for her children. She described behaviors she deemed were inappropriate, such as heavy drinking, nudity, and his consumption of inappropriate sexual content as contributing to her decisions to leave,

> “That’s it, all of it. For me, this is the worst experience of my life. I was forced to divorce my husband because of my children. He was drinking. He walked around the house naked. He was watching porn and all that … I was forced to leave him, rent a house for myself and live alone in this big house that I had to pay for when I helped build the one…I made a good decision for myself and for my children. Yes.” (45-54 years old, Christian)

## Discussion

This qualitative study is the first to explore RC experiences in Mauritius and their intersections with other forms of violence and social-structural factors. RC in Mauritius closely resembled documentation of RC in the literature, taking the form of contraceptive control and pregnancy pressure, co-occurring with other experiences of violence and coercion, and embedded in social norms and structural drivers.

Participants described pregnancy pressure, partner influence over reproductive health decisions, and contraceptive-specific behaviors, including control, refusal, and sabotage, and deception. Although previous RC research exists across African countries, this study introduces nuance by identifying coercion within FAB methods as a salient theme. Several participants reported that their partners deliberately disregarded agreed-upon periods of abstinence during ovulation or failed to withdraw during intercourse. This observation is consistent with previous studies which argue that conceptualizing RC should focus on the intent and control that undermine autonomous decision-making, rather than on any single contraceptive method.^40^

The findings also reveal direct reproductive pressures originating from healthcare providers, in-laws, and immediate family members.^41, 42^ This is consistent with other studies documenting that perpetrators of violence may include individuals beyond intimate partners, such as other members of a woman’s social network.^20, 29, 43^

Participants also described familial pressures to become pregnant or have a child, with increased pressure in cases where a participant expressed a desire not to have children. Some women also reported experiencing biases from healthcare providers based on marital status, religion, and age, which served as barriers to accessing health services. Healthcare providers can have a role in perpetrating RC through bias, incorrect assumptions about patient needs, and explicit refusals to provide certain types of reproductive care, and coercion makes it less likely that patients will be using their preferred contraceptive method.^44, 45^ In contrast, other women reported positive experiences, attributing these to comprehensive information provided by healthcare professionals and a general sense of comfort during healthcare interactions.

Coercive behaviors were closely interconnected, with emotional and physical forms of coercion frequently intersecting in themes such as pregnancy pressure and partner influence over reproductive health decisions. Emotional and physical coercion also overlapped with contraceptive-specific behaviors, including control, refusal, sabotage, and deception. This supports conclusions in the literature that RC is linked to other forms of violence and constitutes a component of broader patterns of abuse and coercion.^43^ The present findings further suggest that RC is embedded within wider patterns of control.

These results highlight societal factors within Mauritian communities that reinforce silence when seeking support for exiting or navigating GBV experiences. Barriers were perpetuated by the police, family members, and, at times, other women in the community. These obstacles were closely linked to gender expectations and prevailing norms patriarchal regarding endurance within relationships and the prescribed role of women, which has been documented in Mauritian society.^16^ Such expectations were transmitted across generations, often by elders or through implicit norms. As a result, women seeking support frequently did not receive assistance and remained in harmful situations.

Furthermore, financial dependence and broader resources further contributed to power imbalances, coerced sexual activity, and restrictions on participants’ ability to leave relationships. The presence of children in a relationship was also identified as a factor that restricts the ability to leave, which is also connected to economic factors. Participants reported relying on partners for the purchase of contraception and for essential provisions such as food and housing. The above, is consistent with recent research indicating an association between financial stress and RC as well as qualitative research findings that perpetrators withhold money as a means of coercing women towards a particular reproductive choice.^21, 46, 47^ Taken together, RC in Mauritius occurs within an interconnected structure of gender norms, community and institutional responses, and economic dependence.

Despite these challenges, women described various forms of resilience and strategies to disrupt cycles of violence or maintain autonomy over their lives and reproductive choices. These strategies included using covert contraceptive methods, asking family members to conceal and store contraceptives, and continuing to receive reproductive services regardless of partner support.

The experiences documented in this study inform the screening of RC from both research and healthcare system perspectives. At the individual level, the findings underscore the importance of addressing RC within the broader context of GBV to validate these experiences and provide appropriate resources and support. Future research should investigate RC in the context of FAB methods, as the present study highlights the need to expand screening and identification practices to encompass a range of pregnancy prevention methods. These findings also emphasize the necessity of establishing safe spaces for reporting GBV and sexual health experiences without fear of retaliation, particularly in small and interconnected communities such as those in Mauritius.

## Strengths and Limitations

A primary limitation of this study is the absence of perspectives from diverse backgrounds in Mauritius, specifically Hindu, Chinese, and Muslim communities. While there were some Muslim participants, incorporating more perspectives would have allowed for a deeper exploration of RC through a wider range of social and cultural lenses. Additionally, as participants were recruited through community organizations, the results may primarily reflect the experiences of individuals already engaged with support services. The experiences of those not connected to formal support systems may differ. Furthermore, this study was limited to women who experienced RC and GBV and did not include perspectives from health care providers or the broader community.

Incorporating these viewpoints would provide greater context for the findings. Despite these limitations, the study offers detailed accounts of RC and contributed to raising awareness within the community, as discussions of RC during community engagement fostered further understanding of its manifestations.

## Conclusion

Access to coercion-free and dignified reproductive experiences and care is a fundamental human right, and individuals experiencing RC should have access to appropriate, stigma-free, and confidential support and care. Our findings contribute to the broader literature on RC and GBV in Africa and globally by providing new insights from Mauritius. To the authors’ knowledge, this study represents the first documentation of RC in Mauritius. Understanding the intersection between RC and other forms of violence is essential to ensure that diverse experiences are recognized and that effective support systems are in place. Future research should include the perspectives of healthcare providers, individuals from various religious and ethnic communities in Mauritius, and participants from different socioeconomic backgrounds.

## Author contributions

**Awa Youm:** Writing-original draft, Writing-review & editing, Investigation, Conceptualization, Methodology, Formal analysis, Funding acquisition, Data curation, Supervision, Validation

**Morgan Wright:** Writing-original draft, writing-review & editing, Formal Analysis

**Jean D.S. Frédéric:** Writing-review & editing, Data curation, Validation

**Rachelle Rosario:** Writing-review & editing, Formal Analysis, Validation

**Marie Chan Sun:** Writing-review & editing, Methodology

**Heather L. McCauley:** Writing-review & editing, Methodology, Funding Acquisition,

**Subasri Narasimhan:** Writing-review & editing, Supervision

## Use of artificial intelligence (AI)

Generative AI was not used in this research for data cleaning, analysis, or for the creation of the original writing in this manuscript.

## Data Availability

To maintain participants' privacy and confidentiality, the data are not publicly available.

## Acknowledgement

The research team deeply thanks the participants in this study who shared their time and their deeply moving stories. We would also like to thank the sexual and reproductive health and rights organizations, and community organizations that supported participant recruitment and acknowledge work they do to ensure agency, dignity, respect and rights for the people of Mauritius.

## List of abbreviations

RC, GBV, IPV, FAB

## References

1. Heise, L., Ellsberg, M., Gottmoeller, M. A. global overview of gender-based violence. International Journal of Gynecology & Obstetrics 2002; 78(supp 1):S5–S14. DOI: 10.1016/S0020-7292(02)00038-3.

2. UN Women. FAQs: Types of violence against women and girls. Date unknown. Available from: https://www.unwomen.org/en/articles/faqs/faqs-types-of-violence-against-women-and-girls

3. World Health Organization. Violence against women. 2026 Jun. Available from: https://www.who.int/news-room/fact-sheets/detail/violence-against-women

4. Brittanica. Mauritius. Available from: https://www.britannica.com/place/Mauritius/Independence

5. World Bank Group. Where we work: Mauritius. Date unknown. Available from: https://www.worldbank.org/ext/en/country/mauritius#tab-about

6. Government of Mauritius. About Mauritius. Date unknown. Available from: https://govmu.org/EN/Pages/exploremauritius.aspx

7. van der Werf, F., Verkuyten, M., Martinovic, B. et al. Forms of blended bicultural identity: Identity conflict and harmony in culturally diverse Mauritius. Journal of Cross-Cultural Psychology 2020; 51(2). DOI: 10.1177/0022022119895316.

8. Government of Mauritius. One of government’s central focus has always been the pursuit of gender equality, states prime minister. 2021 Nov. Available from: https://pmo.govmu.org/Slider/SitePages/One-of-Government%E2%80%99s-central-focus-has-always-been-the-pursuit-of-gender-equality,-states-Prime-Minister.aspx

9. United Nations Mauritius. Address by Ms. Christine N. Umutoni at the workshop on international conventions relating to gender based violence. 2021 Sep. Available from: https://mauritius.un.org/en/146161-address-ms-christine-n-umutoni-workshop-international-conventions-relating-gender-based

10. Statistics Mauritius. Cases of domestic violence escalate in May 2020. 2020 Jun. Available from: http://statsmauritius.govmu.org/Doceuments/Homepage/COVID19/Covid_doc_domestic_violence.pdf#search=domestic%20violence

11. Beebeejaun, A., Appadoo, K. A., Mahadew, R. An assessment of the Mauritian legal and regulatory measures to mitigate domestic violence in the wake of COVID-19: A comparative study with South Africa. International Journal of Law, Policy, and the Family 2022; 36(1):1–21.

12. Darga, L. A., Hurroo, N. Amid optimism on gender equality, Mauritians see gender-based violence as a priority issue to address. Afrobarometer Dispatch No. 532. 2022. Available from: https://www.afrobarometer.org/wp-content/uploads/2022/07/AD532-Amid-optimism-on-gender-equality_Mauritians-see-violence-as-a-priority-issue-Afrobarometer-30june22.pdf

13. Mpako, A., Ndoma, S. Mauritians rank gender-based violence as top women’s-rights issue for government to address. Afrobarometer Dispatch No. 787. 2024. Available from: https://cdn.modernghana.com/images/content/report_content/322202424412-i41p266ffa-ad787-mauritians-rank-addressing-gender-based-violence-as-top-priority-afrobarometer-22march24.pdf

14. Ramtohul, R., Subbarayan, M. S. Gender country profile for the Republic of Mauritius: Final report. United Nations. 2022. Available from: https://africa.unwomen.org/sites/default/files/2023-11/maurituis_gender_equality_profile.pdf

15. Fokeerbux, B. N., Caine, H. A feminist analysis of sexual violence in Mauritius. Journal of Social Policies and Development 2013; (Special Issue 2):40–49.

16. Beebeejaun-Muslum, Z. N. Gender relation, patriarchal control, and domestic violence: A qualitative study in Mauritius. European Journal of Humanities and Social Science 2024; 4(3). DOI:10.24018/ejsocial.2024.4.3.40

17. Bhowon, U., Munbauhal, H. Violence against women: Experience of women in Mauritius. Gender & Behaviour 2005; 1(3):383–395.

18. Republic of Mauritius. Family planning & demographic yearbook 2023. 2024 Dec. Available from: https://health.govmu.org/health/wp-content/uploads/2025/03/FAMILY-PLANNING-AND-DEMOGRAPHIC-YEARBOOK-2023.pdf

19. Centers for Disease Control and Prevention. Appendix F: Classifications for fertility awareness-based methods. 2024 Nov. Available from: https://www.cdc.gov/contraception/hcp/usmec/fertility-awareness-based-methods.html

20. Grace, K. T., Fleming, C. (2016). A systematic review of reproductive coercion in international settings. World Medical and Health Policy 2016; 8(4):382–408. DOI:10.1002/wmh3.209.

21. Moulton, J. E., Corona, M. I. V., Vaughan, C., et al. Women’s perceptions and experiences of reproductive coercion and abuse: A qualitative evidence synthesis. PLoS ONE 2021; 16(12):1–21. DOI:10.1371/journal.pone.0261551.

22. Silverman, J. G., Raj, A. (2014). Intimate Partner Violence and Reproductive Coercion: Global Barriers to Women’s Reproductive Control. PLOS Medicine 2014; 11(9). DOI:10.1371/journal.pmed.1001723.

23. Graham, M., Haintz, G. L., Bugden, M., et al. Re-defining reproductive coercion using a socio-ecological lens: A scoping review. BMC Public Health 2023; 23(1). DOI:10.1186/s12889-023-16281-8.

24. DeLong, S. M., Brooks, M. I., Aliou, S., et al. Married very young adolescent girls in Niger at greatest risk of lifetime male partner reproductive coercion and sexual violence. PLoS ONE 2020; 15(4):1–14. DOI:10.1371/journal.pone.0231392.

25. Wood, S. N., Dozier, J. L., Karp, C., et al. (2022). Pregnancy coercion, correlates, and associated modern contraceptive use within a nationally representative sample of Ethiopian women. Sexual and Reproductive Health Matters 2022; 30(1):572–588. DOI:10.1080/26410397.2022.2139891.

26. Wood, S. N., Kennedy, S. R., Akumu, I., et al. Correlates and contributors of reproductive coercion across the socioecological framework among intimate partner violence survivors in Nairobi, Kenya. Journal of Family Violence 2023; 38(1), 25–38. DOI:10.1007/s10896-022-00374-w.

27. Wood, S. N., Thomas, H. L., Guiella, G., et al. Prevalence and correlates of reproductive coercion across ten sites: commonalities and divergence. Reproductive Health 2023; 20(1). DOI:10.1186/s12978-023-01568-1.

28. Boyce, S. C., Uysal, J., DeLong, S. M., et al. Women’s and girls’ experiences of reproductive coercion and opportunities for intervention in family planning clinics in Nairobi, Kenya: a qualitative study. Reproductive Health 2020; 17(1):1–12. DOI:10.1186/s12978-020-00942-7.

29. Thomas, H. L., Bell, S. O., Karp, C., et al. A qualitative exploration of reproductive coercion experiences and perceptions in four geo-culturally diverse sub-Saharan African settings. SSM - Qualitative Research in Health 2024; 5. DOI:10.1016/j.ssmqr.2023.100383.

30. Chiweshe, M. T., Fetters, T., & Coast, E. Whose bodies are they? Conceptualising reproductive violence against adolescents in Ethiopia, Malawi and Zambia. Agenda: Empowering Women for Gender Equity 2021; 35(3):12–23. DOI:10.1080/10130950.2021.1964220.

31. Senderowicz, L. “I was obligated to accept”: A qualitative exploration of contraceptive coercion. Social Science & Medicine 2019; 239. DOI:10.1016/j.socscimed.2019.112531.

32. Statistics Mauritius. 2022 housing and population census. 2024 May. Available from: https://statsmauritius.govmu.org/Documents/Census_and_Surveys/Census2022/HPC_TR_Vol2_Demography_Yr22.pdf

33. Boswell, R. Unravelling le malaise créole: Hybridity and marginalisation in Mauritius. Identities 2005; 12:195–221. DOI:10.1080/10702890490950574

34. Miles, W. F. S. The creole malaise in Mauritius. African Affairs 1999; 98(391):211–228. DOI:10.1093/oxfordjournals.afraf.a008008

35. O’Brien, B. C., Harris, I. B., Beckman, T. J., et al. Standards for reporting qualitative research: A synthesis of recommendations. Academic Medicine 2014; 89(9):1245–1251. DOI:10.1097/ACM.0000000000000388

36. Mauritius Attractions. Know the districts before you go. Date unknown. Available from: https://mauritiusattractions.com/mauritius-districts-map-i-68.html

37. McCauley, H. L., Silverman, J. G., Jones, K. A., et al. Psychometric properties and refinement of the reproductive coercion scale. Contraception 2017; 95(3):292–298. DOI:10.1016/j.contraception.2016.09.010.

38. SocioCultural Research Consultants, LLC, developer. Dedoose [computer software]. Version 9.2.5. Los Angeles, California: SocioCultural Research Consultants; 2024. Available from: https://www.dedoose.com.

39. Statistics Mauritius. Household budget survey 2023: Preliminary results. 2025 Feb. Available from: https://statsmauritius.govmu.org/Documents/Census_and_Surveys/HBS/Analytical_Report_HBS2023_100225.pdf

40. Tarzia L., Hegarty K. A conceptual re-evaluation of reproductive coercion: centring intent, fear and control. Reprod Health. 2021;18(1):87. DOI:10.1186/s12978-021-01143-6.

41. Boulebsol, C., Lévesque, S., Cousineau, M.-M. Absent, allies, accomplices or perpetrators? Four role types family members and in-laws play in the context of reproductive coercion. Journal Fam Viol 2025. DOI:10.1007/s10896-025-01010-z

42. Pearson, E. E., Aqtar, F., Paul, D., et al. ‘Here, the girl has to obey the family’s decision’: A qualitative exploration of the tactics, perceived perpetrator motivations, and coping strategies for reproductive coercion in Bangladesh. SSM - Qualitative Research in Health 2023; 3(100243). DOI:10.1016/j.ssmqr.2023.100243

43. McCauley, H. L., Falb, K. L., Streich-Tilles, T., et al. Mental health impacts of reproductive coercion among women in Côte d’Ivoire. International Journal of Gynecology & Obstetrics 2014; 127:55–59. DOI:10.1016/j.ijgo.2014.04.011.

44. Saldanha, S., Botfield, J. R., Mazza, D. Healthcare provider perspectives on their role in perpetrating and perpetuating reproductive coercion: A qualitative study. BMC Health Services Research 2025; 25:1–14. DOI:10.1186/s12913-025-13240-4

45. Swan, L. E. T., Cannon, L. M., Lands, M., et al. Patient preferences or provider pressure? The relationship between coercive contraceptive care and preferred contraceptive use. Healthcare 2025; 13(2):145. DOI:10.3390/healthcare13020145

46. Tarzia L., Douglas H., Sheeran N. Reproductive coercion and abuse against women from minority ethnic backgrounds: Views of service providers in Australia. Culture, Health & Sexuality 2022; 24(4), 466–481. DOI:10.1080/13691058.2020.1859617

47. Tarzia, L., Egan, N., Harris, M. L., et al. Prevalence and predictors of reproductive coercion and abuse by a partner in national population sample in Australia. Journal of Interpersonal Violence 2025; 1–27. DOI:10.1177/08862605251372576

